# Peer Navigation to Prevent Engagement Failure for Youth with HIV: A Randomized Clinical Trial

**DOI:** 10.64898/2026.12.08.26369936

**Authors:** Lisa L. Abuogi, April Ratliff, Lina M. Montoya, Edwin Nyagesoa, Jayne Lewis-Kulzer, Evelyne Nyandieka, Gladys Ontuga, Isaya Opondo, Eliud Akama, Harriet F. Adhiambo, Norton Sang, Charles W. Goss, Elizabeth A. Bukusi, Elvin Geng

**Author notes:** Corresponding author: Lisa Abuogi, 13123 E 16^th^ Ave, Mail Stop 055, Aurora, CO, USA 80045.

## Abstract

**Background:** Adolescents and young adults living with HIV (AYAH) experience disproportionately high rates of treatment disengagement and virologic failure. Electronic peer support may improve engagement while increasing reach, flexibility, and scalability. We evaluated the effectiveness of a structured electronic peer navigation intervention in preventing treatment engagement failures among AYAH in Kenya.

**Methods:** 617 AYAH aged 14-24 years with phone access from three HIV clinics in Kisumu County, Kenya were randomized to 12 months of electronic peer navigation (n=310) or standard of care (SOC; n=307); 571 were included in analyses. Electronic peer navigation comprised structured phone-based peer support and biweekly text messages. SOC included guideline-based HIV care, youth-friendly clinic services, and unstructured peer support. The primary outcome was treatment engagement failure (missed visit >14 days, viral failure, clinical non-adherence, or death). Modified intention-to-treat analyses using targeted maximum likelihood estimation assessed intervention effects.

**Findings:** Median age was 21 years (interquartile range (IQR) 18,23) and 29.2% were male. Over one year, 85 (29.9%) SOC and 70 (24.4%) peer navigation participants experienced failure. The adjusted risk difference (aRD) for electronic peer navigation was lower versus SOCc but did not reach statistical significance:-0.06 (95% Confidence Interval (CI) -0.13, 0.02; p = 0.19). Cumulative probability of retention failure was 22.5% among SOC participants and 15.3% in electronic peer navigation participants (aRD = -0.07, 95% CI -0.13 to 0.00075, p = 0.05). Subgroup analyses suggested lower failure risk with electronic peer navigation versus SOC among males (RD = -0.15, 95% CI -0.29, -0.01), those with a non-parental caregiver (RD = -0.11, 95% CI -0.22, 0.0008), those with primary school as highest education level (RD = -0.14, 95% CI -0.26, -0.01), and those aged 14-15 (RD = -0.22, 95% CI -0.39, -0.04).

**Conclusions:** Treatment engagement failures remain common in AYAH in Kenya. While retention failures are reduced in AYAH receiving electronic peer navigation, combined retention failures were lower, but not statistically significant. Exploratory subgroup analyses suggests potential benefits for males , younger adolescents, and those with less education . This trial provides important evidence on the effectiveness of remotely delivered peer navigation for AYAH in a resource-constrained setting, highlighting both its potential benefits and the need to optimize intervention intensity and delivery.

**Clinical Trial Number:** Clinicaltrials.gov, NCT04432571, https://clinicaltrials.gov/study/NCT04432571

## Introduction

Peer-based interventions in which individuals with lived experience provide emotional, information, or practical support are both appealing and effective for people living with HIV(1). Peers may have particularly important impacts on adolescents and young adults with HIV (AYAH), for whom peers can address unique developmental processes such as navigating growing autonomy, identify formation, and emerging relationships (2, 3). Young people living with HIV experience higher treatment disengagement and viral failure than other age groups (4, 5). Therefore, novel interventions are urgently needed.

To date, however, rigorous evaluation of the impact of peer interventions for AYAH are limited with mixed results from peer support trials in various African settings (6–9). Studies of electronic or mobile health interventions limited to unidirectional contact through text messaging, web-based support, or digital support groups have not shown consistent effectiveness.(3, 10, 11) Additionally, some studies have shown reaching young people for navigation encounters is challenging given competing demands for schooling, social instability, and other factors (2). Additional approaches to facilitate peer contact that leverage the growing availability of mobile technologies and move beyond unidirectional interactions, have not been examined in depth (10, 12–14). While face-to-face peer encounters may offer better opportunity for relational connectivity, electronic contacts can potentially preserve more confidentiality, extend reach, and provide access after normal working or school hours (12, 15).

In this study we evaluated the effectiveness of a structured, virtual peer-led support intervention (electronic navigation or eNAV) for preventing treatment engagement failures among AYAH in Kisumu County, Kenya. We hypothesized that electronic peer navigation would provide both instrumental (e.g., problem solving) as well as affective (psychosocial support) utility and therefore reduce missed visits and viremia. In addition, if successful, electronic peer navigation may be more scalable and sustainable, particularly given shifts in global funding for HIV programs (16).

## Methods

The Adapt for Adolescents (A4A) study is a sequential multiple assignment randomized trial (SMART) conducted at three government health facilities in Kisumu County, Kenya (Clinicaltrials.gov NCT04432571) (17). The overall goal of the A4A Study is to evaluate adaptive strategies for engaging AYAH in HIV treatment. In Stage 1, participants were randomized to interventions intended to prevent treatment failures (defined as missed clinic visits ≥ 14 days, clinical non-adherence, or virological failure ≥ 200 copies/ml) during year 1. In Stage 2, participants who experienced a treatment failure were re-randomized to higher intensity interventions aimed at re-engagement and achievement of viral suppression. This manuscript presents findings from the prespecified Stage 1 analysis, evaluating the effectiveness of electronic peer navigation to prevent treatment failure in AYAH.

## Participants

AYAH participants were enrolled from April 2021 to March 2022 and followed for one year. Eligible participants were ages 14-24 years, HIV-seropositive, current on ART, living in Kisumu County for at least six months to exclude temporary residents, aware of their HIV status, able to read or be read text messages, and willing to be contacted by the clinic if they missed an appointment. Further, those who shared a phone with someone must have disclosed their HIV status to that person. In Stage 1, those without phone access or who shared a phone were assigned to the standard of care and excluded from analysis because they were unable to receive electronic peer navigation. Participants were recruited at study sites by referral from site staff or review of HIV treatment registers. Study clinics were Ministry of Health facilities in urban and peri-urban locations and were selected based on patient volume, study logistics, and in consultation with county and facility management. All participants received reimbursement for time and transportation costs at time of enrollment equivalent to approximately $5 (Kenyan Shilling 500). Participants 18 years of age and older provided written consent, while those under 18 years provided assent and a parent or legal guardian provided consent. For participants who were unable to read or write, the consent form was read aloud in the presence of an impartial witness, and consent was documented using a thumbprint in place of a written signature.

## Interventions

Electronic peer navigation was tailored through participatory qualitative methods prior to implementation (18, 19). Peer navigators were young adults living with HIV ages 21-28 years. Peer navigators completed a 10 day in-person training covering comprehensive HIV care, adherence, positive living, adolescent development, principles of psychosocial counseling, confidentiality, and disclosure. The training also incorporated motivational interviewing, the behavior change model, and peer-to-peer engagement strategies. An experienced peer navigator coach supervised peer navigators and conducted quarterly debriefs and bi-annual training. Each navigator was assigned up to 20 participants and conducted sessions with participants every two weeks for two months, then monthly for one year or until a treatment failure led to re-randomization to Stage 2. The first session was in-person to build rapport; subsequent sessions occurred by phone or WhatsApp per participant preference. Sessions included 1) rapport building, 2) participant’s understanding of their HIV treatment, 3) barriers to adherence, viral suppression, and clinic visit attendance, 4) treatment education and myth resolution, 5) problem solving, 6) psychosocial support, and 7) care navigation (e.g., visit re-scheduling or medication refill support). Navigators referred participants to higher levels of care as appropriate. Between sessions, short message service (SMS) or WhatsApp messaging was used as needed and participants were encouraged to meet their navigator at clinic visits. Participants in the eNAV arm also received bi-weekly automated SMS messages adapted and tailored prior to launch of the trial promoting health, clinic attendance, and medication adherence using coded language recommended by AYAH during pre-trial activities (18). Supplemental Material 1.

## Standard of Care

HIV services were provided by Kenya Ministry of Health staff following national guidelines on care of AYAH outlined in Kenya’s Adolescent Package of Care and ART guidelines (20).

Unstructured peer support is provided by adolescent and young adult peer educators. Viral load testing was recommended available every 6 months for those 14-24 years of age and annually for adults over 24 years of age per Kenya national ART guidelines (21). Viral failure levels were defined using national guidelines (initially ≥ 1000 copies/ml, updated in May 2022 to ≥ 200 copies/ml) [(21, 22)]. All clinics had youth-centered clinics for AYAH, which include separate clinic space as well as trained clinical and peer support staff.

## Outcomes

The primary outcome for Stage 1 was treatment engagement failure defined as the first episode of any of the following events by 12 months following study enrollment: 1) missed clinic visit (defined as ≥ 14 days late for a scheduled clinic or pharmacy visit); 2) viral failure (defined as a high viral load more than 3 months after ART initiation: ≥ 200 copies/ml from enrollment up to 12 months with a three month extended window up to 15 months; 3) clinical non-adherence (defined as clinical documentation reporting participant to be off ART and lack of viral load testing); or 4) death.

## Randomization

Eligible Stage 1 participants were randomly assigned 1:1 to electronic peer navigation or SOC using block randomization with stratification by age 14-19 or 20-24 years. A randomization schedule was generated by an independent statistician. Study staff then received treatment assignments in sequentially numbered sealed envelopes. It was not possible to blind study or clinic staff to treatment assignments; however, the principal investigators, the statistician, and the analyst remained blinded. Changes in Kenya’s national viral load thresholds during the study resulted in 46 participants (23 per study arm) who met criteria for treatment engagement failure not being re-randomized to Stage 2 interventions as required by the study protocol. These participants were excluded from the modified intention-to-treat analysis.

## Data Sources and Measurement

Data was collected via abstraction from medical records and surveys (17). Socio-demographic (e.g., age, sex) and clinical variables (e.g., date of enrollment, HIV diagnosis date, World Health Organization (WHO) stage, ART initiation date, pharmacy refill, visit dates, viral load, pregnancy status, etc.) were abstracted by the research team from Ministry of Health clinical care forms into REDCap. When viral loads or retention data were missing, chart review and field tracing were used to locate all available information, and any cases still unresolved were classified through an adjudication process (viral load as suppressed, unsuppressed, or truly missing; care status as on ART or lost to follow-up) by the research team (17). Surveys were administered by research assistants in the participants preferred language (Dhuluo, Kiswahili, or English) at study enrollment and 12-months post-enrollment. Surveys included standardized measures which assessed additional socio-demographic information, general and mental health, and psychosocial factors including substance and alcohol use.

## Statistical Analyses

### Sample size

Based on pre-study field data, we anticipated the one-year cumulative incidence of a missed visit would be 40%, with an additional 15% incident viremia among those remaining in care. We also estimated <0.5% cumulative incidence of death resulting in a total of approximately 50% who would experience the primary failure outcome in the standard of care arm. With approximately 880 initial participants with approximately 5% to 10% censoring due to withdrawal in year one and using an alpha of 0.05 for a two-sided hypothesis test, we would be powered at 99% to detect an anticipated absolute difference of 15% and at >80% to detect a difference of 10% between the two arms.

### Primary Analysis

We used a modified intention to treat (mITT) approach including all participants randomized to SOC or eNAV, excluding those 46 participants (23 per arm) who did not undergo Stage 2 re-randomization as required by protocol due to changes in national guideline viral load thresholds. Because exclusions were balanced across study arms and arose from changes in national guidelines rather than treatment assignment, between arm comparisons were unaffected.

### Sensitivity Analysis

A sensitivity analysis was conducted to ensure the exclusion of participants described above did not impact findings, and to evaluate the robustness of our primary findings. Specifically, we repeated the primary analysis including the 46 participants who were excluded from the mITT analysis. The effects of interest were re-estimated using the same estimators as in the primary and secondary analyses. Effect estimates, confidence intervals, and statistical significance were compared across these two study populations to assess the stability of our results.

Missing covariate data were handled using median imputation (continuous variables) or re-sampling from non-missing values (categorical variables); both WHO stage and age at HIV diagnosis required this approach.

The proportion of participants experiencing engagement failure in year one was compared between arms with an unadjusted Pearson’s Chi-square test (after removing cases with an unadjudicated missing viral load). For greater precision, the average treatment effect (ATE) was estimated using targeted maximum likelihood estimation (TMLE), adjusting for sex, age, WHO stage, alcohol use, site, and education level.

### Secondary Analysis

Time-to-event analyses estimated the cumulative probability of retention-based failure was using the Kaplan Meier estimator and log-rank test, right-censored at withdrawal, transfer-out of clinic, or death. Standard error estimates were conducted using Greenwood’s formula. Retention alone was also examined by assessing the proportions of subjects with a missed visit >14 days and estimating risk differences (RD) and confidence intervals (CI) using Wald methods. Groups were compared using Pearson’s Chi Square test (α = 0.05). Covariate-adjusted RDs were compared using TMLE, as described above.

## Subgroup Analysis

*A priori* subgroup analyses examined heterogeneity by age (14-19 vs. 20-24 years), sex, WHO stage, and site. Exploratory subgroups included primary caregiver category and education level. Covariate-adjusted risk differences (RDs, eNAV minus SOC; same set of covariates adjusted for as in primary analysis) for engagement failure within each subgroup were estimated using TMLE as described above.

Analyses were conducted using R version 4.6.0 with the *tmle* and *survival* R packages,.(23, 24)

### Fidelity

Fidelity of intervention delivery was defined as attempting ≥ 80% of the minimum expected Navigator calls based on the amount of time that a patient spent in Stage 1, regardless of engagement outcome; successful contact required ≥ one minute of documented interaction.

Among eNAV participants, a chi square test compared engagement failures between those meeting and not meeting fidelity. The primary outcome was re-examined after excluding eNav participants below the fidelity threshold.

### Ethical Considerations

Ethical approval for this study was provided by the Kenya Medical Research Institute’s (KEMRI) Scientific and Ethics Review Unit (SERU) (#3986) and, in the US, the Washington University in St. Louis Institutional Review Board (#202006141)served as the single IRB of record for the University of Colorado Denver and University of California San Francisco.

## Results

Of 1,120 screened, 880 participants were enrolled. After excluding 255 participants without phone access and eight who were immediately eligible for re-randomization to Stage 2, 617 participants were randomized to electronic peer navigation (N=310) or SOC (N=307). (Figure 1) In total, 571 out of 617 (92.5%) Stage 1 randomized participants were evaluated in the primary analysis, with 23 from each arm excluded due to pre-enrollment failure. Included participants were a median age of 21 years (interquartile range (IQR) 18, 23), 29.2% were male, and median duration of 5.4 years of ART at enrollment (IQR 2, 11). Demographic, psychosocial, and clinical characteristics were well balanced between arms.

**Figure 1.**
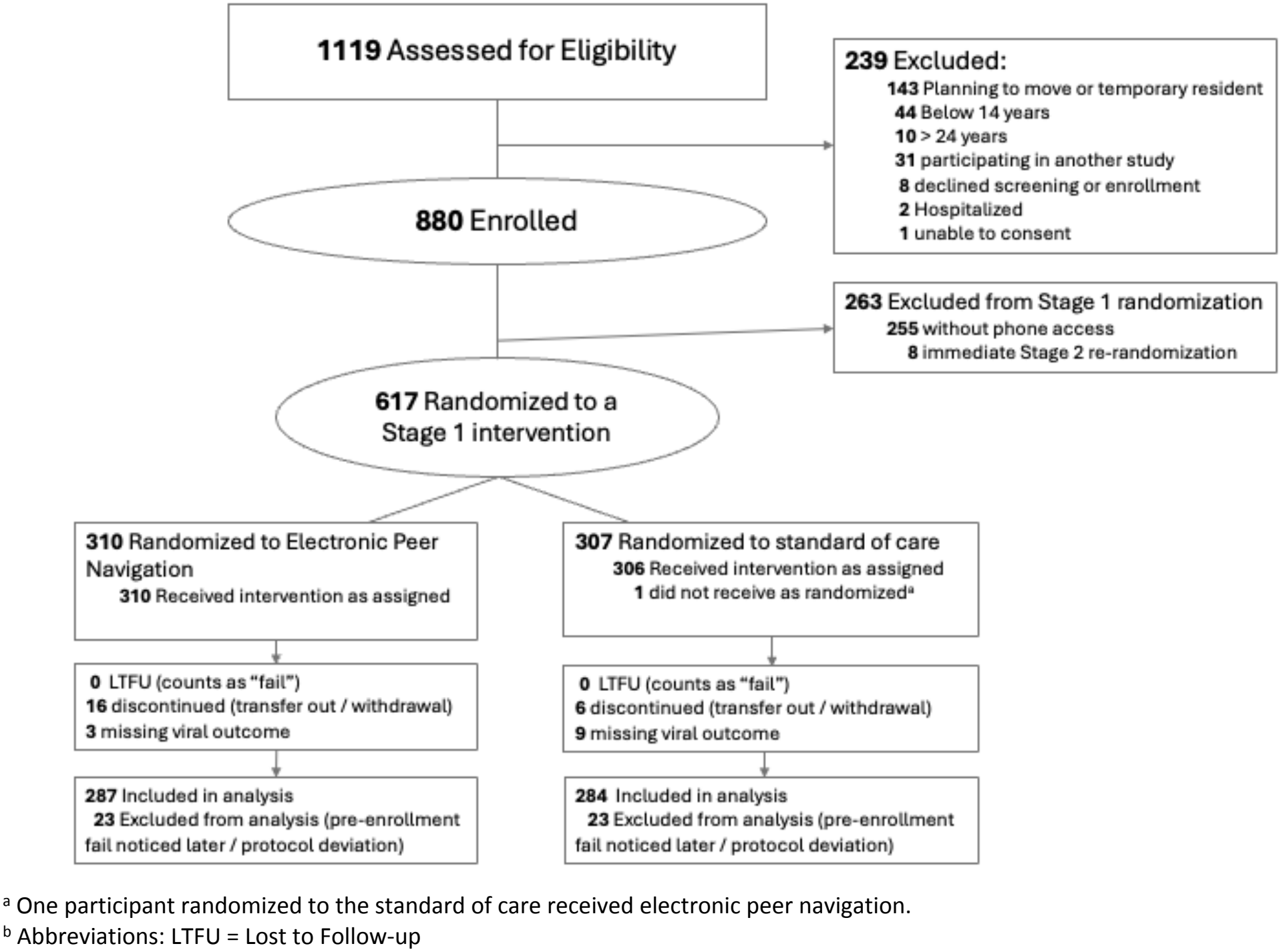
Study Consort Flow Diagram. ^a^ One participant randomized to the standard of care received electronic peer navigation. ^b^ Abbreviations: LTFU = Lost to Follow-up

**Figure 2.**
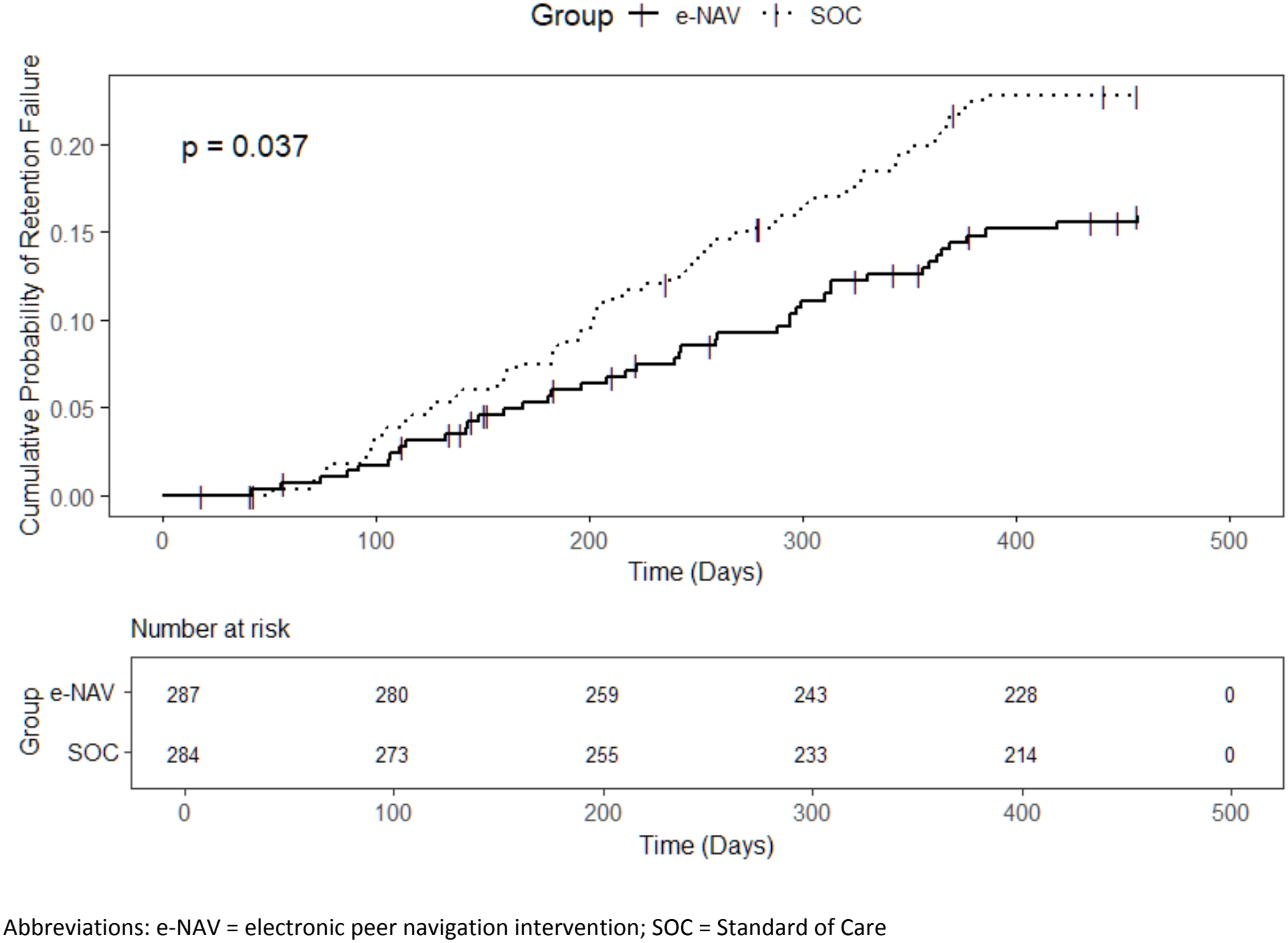
Cumulative failure probability during year 1, retention only (death = censor) after removing participants with pre-enrollment fails (n = 571). Log-rank p = 0.037. Abbreviations: e-NAV = electronic peer navigation intervention; SOC = Standard of Care

**Figure 3:**
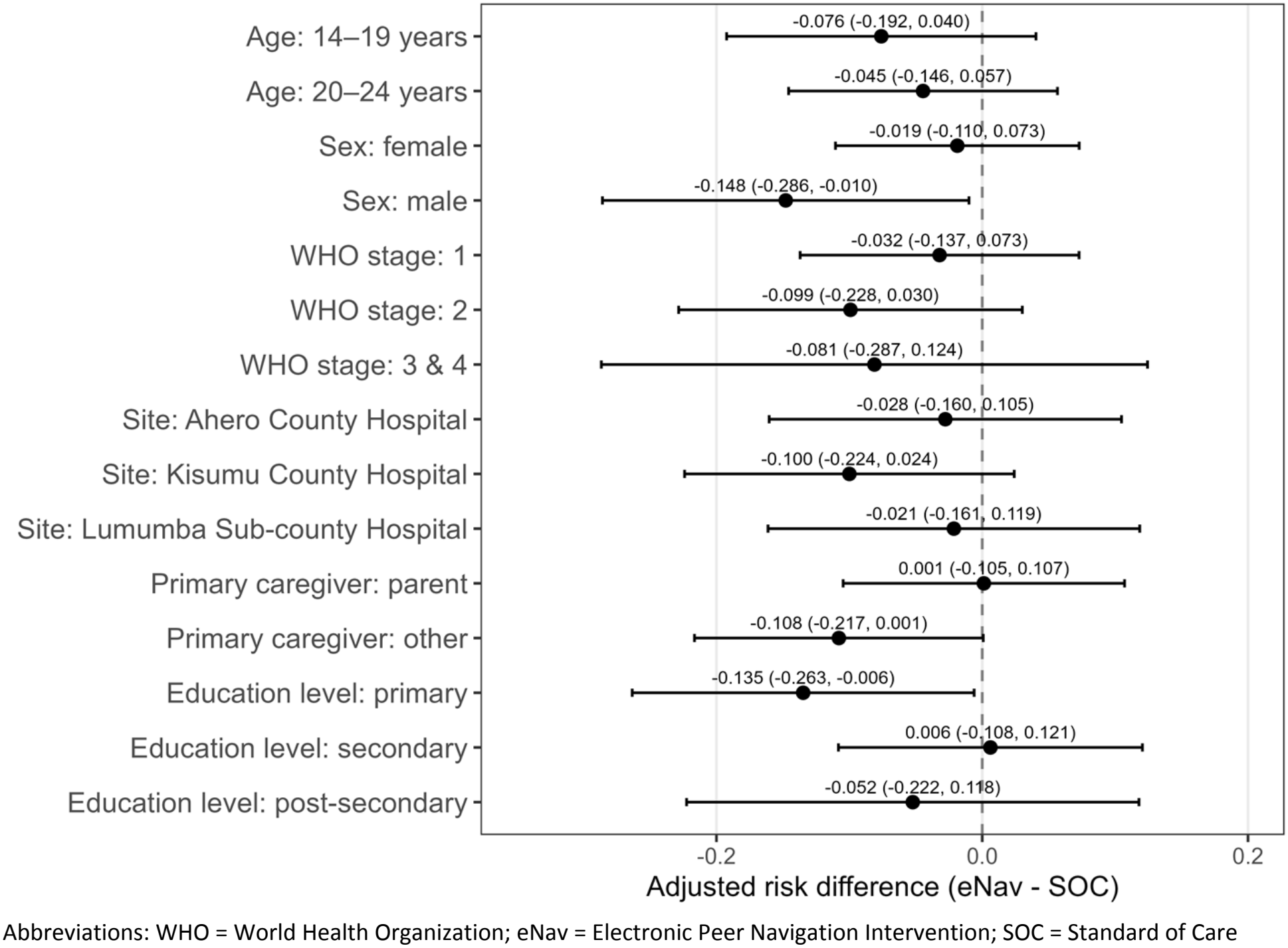
Exploratory Subgroup Analysis. (Negative risk difference favors electronic peer navigation.) Abbreviations: WHO = World Health Organization; eNav = Electronic Peer Navigation Intervention; SOC = Standard of Care

Over one year of follow up, 70 eNAV (24.4%) and 85 SOC (29.9%) participants experienced treatment engagement failure. Among the 155 participants with failures, 93 (60.0%) were missed visits (36 eNAV, 57 SOC), 54 (34.8%) were high viral loads (30 eNAV, 24 SOC), 6 (3.9%) were clinical non-adherence (three per arm), and two (1.3%) were deaths (one per arm). Fifteen (5.3%) SOC participants had missing outcomes (including those who transferred out, withdrawals, or missing VL) as did 19 (6.7%) eNAV participants. A total of 186 (65.5%) participants in SOC and 203 (70.7%) in eNAV completed one year of follow up with no engagement failure. The risk of engagement failure was directionally lower in the eNAV arm but did not differ significantly between groups, in both unadjusted (RD -0.06, 95% CI -0.13 to 0.02; p = 0.19) and adjusted(a) (aRD -0.05, 95% CI -0.13 to 0.02; p = 0.18) TMLE analyses.

Sensitivity analysis including the 46 subjects who were previously excluded due to pre-enrollment viral failure showed similar results. The risk difference from the full-sample analysis was in the same direction as the primary analysis results for both the unadjusted (RD -0.04, 95% CI -0.115 to 0.035; p = 0.34) and the TMLE adjusted results (aRD -0.04, 95% CI –0.12 to 0.034, p = 0.29). The secondary outcome was also re-examined in this sample, using survival analyses to explore the retention-based outcome. Similar to the main analysis, covariate-adjusted Cox models indicated a directionally higher risk of missed visits in SOC compared to those in the eNAV, however, the difference was not statistically significant (HR 1.33, 95% CI 0.92 to 1.92; p = 0.12).

Survival analyses examining time until first retention-based failure revealed that cumulative probability of retention failure was lower in the eNAV arm (14.1%, 95% CI 9.87 to 18.1) versus SOC (20.6%, 95% CI 15.8 to 25.2, p = 0.04) at 12 months.

Considering retention-based failures (e.g., missed visits ≥ 14 days) only, regardless of which type of failure occurred first, 64 of 284 SOC participants (22.5%) and 44 of 287 eNAV participants (15.3%) had a retention failure during year one (unadjusted RD of -0.07, 95% CI - 0.13 to 0.00030, p = 0.06) and using TMLE to adjust for baseline covariates, aRD = -0.07, 95% CI -0.13 to 0.00075, p = 0.05). Across pre-specified subgroups, the treatment effect (risk of failure: eNav-SOC) among male participants was lower (RD = -0.15, 95% CI -0.29, -0.01, p = 0.04).

Exploratory subgroup analyses indicated that eNAV participants whose primary caregiver was not a parent (RD = -0.11, 95% CI -0.22, 0.0008), and those whose highest level of education was primary school (RD = -0.14, 95% CI -0.26, -0.01) had lower risk of failure than their SOC counterparts. When examining finer age categories, participants aged 14-15 years receiving eNAV also demonstrated lower risk of failure (RD = -0.22, 95% CI -0.39, -0.04).

Among the 287 participants assigned to eNAV and included in this analysis, 277 (96.5%) participants received the pre-specified number of calls to reach the fidelity threshold, defined as 80% of expected number of calls for time spent in study. Among contact attempts by navigators, 52.6% resulted in successful contact with the participant. Given the high overall fidelity, receiving intervention fidelity was not associated with different rates of engagement failure.

## Discussion

In this trial of AYAH in Kenya, we examined whether a structured electronic peer navigation results in reduced treatment engagement failures compared to the standard of care. Engagement failure among AYAH did not differ significantly between the treatment arms, however, the cumulative probability of retention failures was higher in the standard of care, and exploratory findings indicate that electronic peer navigation may improve engagement for certain groups including those 14-15 years of age. These findings highlight the potential for electronically delivered peer interventions to support retention in AYAH who continue to face substantial challenges in lifelong HIV treatment engagement (25).

This study contributes important evidence to sparse literature rigorously evaluating structured peer interventions for AYAH and using virtual modalities (2, 7, 26). While peer approaches for adults with HIV have shown impact on adherence and retention, evidence for AYAH remains limited and most studies focus on in-person approaches that may not align with the preferences or realities of digitally engaged youth (2, 6, 16, 27). In this study, electronic peer navigation showed a non-significant trend toward reducing the combined risk of viral failure and missed visits compared to the standard of care for AYAH. Other peer interventions, both in-person and electronic, for AYAH have similarly shown mixed findings. For example, a randomized trial of combined in-person peer and caregiver support for AYAH in Zambia showed reduced stigma but not difference overall in viral suppression while a trial of peer home visits in Cameroon showed improvements in adherence and viral suppression in 15–19-year-olds with HIV (8, 9). Similarly, trials using mostly text message approaches for AYAH have not shown impact on adherence, retention, and viral suppression (10, 13, 14, 28) while a peer mentorship approach via mobile phone in South Africa demonstrated linkage to care but viral suppression was not different compared to the control arm.(29)

Viral suppression requires both consistent medication adherence and clinic visit attendance for medication refills (30) and most mHealth interventions for AYAH have not shown impact on viral suppression(12). Virtual peer-based interventions may mitigate difficulties associated with daily medication adherence but not fully overcome such challenges. It is notable that since participants receiving peer navigation had fewer missed visits, they had more opportunities to have routine viral load assessment than those in the standard of care arm possibly leading to ascertainment bias. Additionally, preventing viral failure may require more intense or combined strategies such as in-person peer support, family-focused support, and drug resistance testing for example. Stage 2 interventions in the A4A study will evaluate more intensive in-person peer navigation and conditional cash transfers.

Interestingly, exploratory analyses pointed to potentially larger benefits of electronic peer navigation among groups facing greater structural or developmental vulnerabilities including younger adolescents 14-15 years, those with only primary education, and those whose primary caregiver was not a parent. Similarly, Denison, et. al.’s study in Zambia showed greater impact in AYAH in the pediatric clinic setting and peer support trial in Zimbabwe included a younger age cohort of 15–19-year-olds (8, 9). These findings are hypothesis-generating and warrant further exploration.

This study is among the largest randomized trials of a peer-led intervention for AYAH (6, 12). Stage 1 was embedded in a rigorous SMART design supporting robust causal inference and the evaluation of adaptative intervention strategies (31). The intervention was youth-centered and co-designed with AYAH to enhance acceptability, and its high fidelity within public HIV clinics in Kenya demonstrates real-world feasibility. Several limitations are noted. A substantial portion of AYAH lacked phone access at enrollment and were therefore unable to receive electronic peer navigation. While African youth phone access is high, phone ownership is lower, potentially limiting the reach of electronic peer-led interventions (32, 33). Also, evolving national guidelines on viral load thresholds required protocol changes during the study, though sensitivity analysis including affected participants showed a similar non-significant reduction in engagement failure in the intervention arm.

## Conclusions

Given that AYAH continue to experience high levels of treatment engagement failures, electronic peer navigation may contribute to improving care engagement in certain subgroups and retention overall. While strategies to increase engagement may require more intensive in-person interactions and other multi-component interventions, electronic navigation provides an adaptable platform that may be utilized to advance progress towards optimizing outcomes in this important population.

**Table 1:** Baseline characteristics of adolescents and young adults living with HIV randomized to Stage 1 interventions by study arm.^a^.

|  | **Total** | **Electronic Peer Navigation<br>N=287** | **Standard of Care<br>N=284** |
|---|---|---|---|
| Sex, male (%) | 162 (29.2) | 86 (30.0) | 76 (26.8) |
| Age (median (IQR)) | 21 (18, 23) | 21 (17, 23) | 21 (18, 23) |
| Median age at HIV diagnosis (IQR) | 14.69 (7.1, 19.99) | 14.7 (7.39, 19.99) | 14.68 (6.51, 19.97) |
| Median years on ART (IQR) | 5.43 (1.97, 10.96) | 5.44 (1.85, 10.69) | 5.36 (2.32, 11.12) |
| WHO stage<sup>b</sup> (%) |  |  |  |
| Stage 1 | 318 (55.7) | 172 (59.9) | 146 (51.4) |
| Stage 2 | 161 (28.2) | 71 (24.7) | 90 (31.7) |
| Stage 3 & 4 | 92 (16.1) | 44 (15.3) | 48 (16.9) |
| Site (%) |  |  |  |
| Ahero County Hospital | 175 (30.6) | 89 (31.0) | 86 (30.3) |
| Kisumu County Referral Hospital | 201 (35.2) | 101 (35.2) | 100 (35.2) |
| Lumumba sub-County Hospital | 195 (34.2) | 97 (33.8) | 98 (34.5) |
| Caregiver Group (%) |  |  |  |
| Self | 78 (13.7) | 45 (15.7) | 33 (11.6) |
| Parent | 271 (47.5) | 133 (46.3) | 138 (48.6) |
| Partner | 109 (19.1) | 54 (18.8) | 55 (19.4) |
| Immediate relative | 105 (18.4) | 50 (17.4) | 55 (19.4) |
| Other guardian | 8 (1.4) | 5 (1.7) | 3 (1.1) |
| Highest Level of Education (%) |  |  |  |
| Primary school | 181(31.7) | 98 (34.1) | 83 (29.2) |
| Secondary school | 279 (48.9) | 133 (46.3) | 146 (51.4) |
| Pre-university, college, vocational training | 95 (16.6) | 51 (17.8) | 44 (15.5) |
| University | 16 (2.8) | 5 (1.7) | 11 (3.9) |
| Depressive symptoms (%) |  |  |  |
| None | 464 (81.3) | 232 (80.8) | 232 (81.7) |
| Mild | 87 (15.2) | 42 (14.6) | 45 (15.8) |
| Moderate | 17 (3.0) | 12 (4.2) | 5 (1.8) |
| Moderately Severe | 3 (0.5) | 1 (0.3) | 2 (0.7) |
| Any depression (%) | 107 (18.7) | 55 (19.2) | 52 (18.3) |
| Anxiety symptoms (%) |  |  |  |
| Minimal | 481 (84.2) | 239 (83.3) | 242 (85.2) |
| Mild | 84 (14.7) | 45 (15.7) | 39 (13.7) |
| Moderate/severe | 6 (1.1) | 3 (1.0) | 3 (1.1) |
| Any anxiety (%) | 90 (15.8) | 48 (16.7) | 42 (14.8) |
| Food insecurity (%) |  |  |  |
| None | 182 (31.9) | 95 (33.1) | 87 (30.6) |
| Mildly | 66 (11.6) | 26 (9.1) | 40 (14.1) |
| Moderate | 159 (27.8) | 84 (29.3) | 75 (26.4) |
| Severe | 164 (28.7) | 82 (28.6) | 82 (28.9) |
| Any perceived or enacted stigma<sup>c</sup> (%) | 411 (72) | 203 (70.7) | 208 (73.2) |
| Any internalized stigma (%) | 530 (92.8) | 269 (93.7) | 261 (91.9) |
| Alcohol use concern, yes (%) | 17 (3.0) | 10 (3.5) | 7 (2.5) |
| Water source (%) |  |  |  |
| Other | 55 (9.6) | 28 (9.8) | 27 (9.5) |
| private dug well | 53 (9.3) | 29 (10.1) | 24 (8.5) |
| public dug well | 68 (11.9) | 31 (10.8) | 37 (13.0) |
| public tap or standpipe | 276 (48.3) | 140 (48.8) | 136 (47.9) |
| tap in residence | 119 (20.8) | 59 (20.6) | 60 (21.1) |
| Household electricity, yes (%) |  |  |  |
| Yes | 438 (76.7) | 224 (78.0) | 214 (75.4) |
| Attending school (%) | 264 (46.2) | 127 (44.3) | 137 (48.2) |
| Enrolled in boarding school (%) | 19 (3.3) | 6 (2.1) | 13 (4.6) |

<sup>a</sup> Continuous variables are summarized as mean ± SD or median (IQR), as appropriate. Group comparisons used Welch’s *t*-test or Wilcoxon rank-sum test for continuous variables and Chi-square or Fisher’s exact test for categorical variables.
<sup>b</sup> WHO stage at enrollment to HIV care. 83 values were missing and were imputed (re-sampled from non-missing values)
<sup>c</sup> Proportion of respondents who agreed to any of the stigma questions related to perceived & enacted stigma.
<sup>d</sup> Abbreviations: WHO = World Health Organization

## Author Contributions

Drs Abuogi and Geng had full access to all of the data in the study and take responsibility for the integrity of the data and the accuracy of the data analysis.

*Concept and Design*: Abuogi, Kulzer, Montoya, Akama, Geng

*Acquisition, analysis, or interpretation of data*: Abuogi, Nyagesoa, Lewis-Kulzer, Nyandieka, Ontuga, Opondo, Akama, Adhiambo, Sang, Goss, Bukusi, Geng.

*Drafting of manuscript:* Abuogi and Ratliff.

*Critical Review of the manuscript for important intellectual content:* Abuogi, Nyagesoa, Lewis-Kulzer, Nyandieka, Ontuga, Opnodo, Akama, Adhiambo, Sang, Goss, Bukusi, Geng.

Statistical analysis: Ratliffe and Goss

Obtained funding: Abuogi, Lewis-Kulzer, Geng.

*Administrative, technical, or material support:* Nyagesoa, Lewis-Kulzer, Nyandieka, Ontuga, Oponodo, Akama, Adhiambo, Sang, Bukusi.

*Supervision:* Abuogi, Bukusi, Geng.

## Acknowledgements

The authors acknowledge the study and facility staff, Director KEMRI, the Kisumu County Health Management Team, and HIV implementing partner the Center for International Health, Education and Biosecurity (CIHEB), University of Maryland for their support of this study.

## Disclaimer

This publication was supported by Award Number R01NR018801 from NINR. Its contents are solely the responsibility of the authors and do not necessarily represent the official views of the NINR or the National Institutes of Health.

## Data Availability Statement

Deidentified individual participant data that underlie the results reported in this article (including demographic, clinical, and outcome measures) will be made available upon reasonable request. Also available will be the study protocol, statistical analysis plan, and the analytic code used to generate the results.

## List of abbreviations

A4A: Adapt for Adolescents
aRD: Adjusted Risk Difference
ART: Antiretroviral Therapy
ATE: Average Treatment Effect
AYA: Adolescent and Young Adult
AYAH: Adolescents and Young Adults Living with HIV
CI: Confidence Interval
CIHEB: Center for International Health, Education and Biosecurity
eNAV: Electronic Peer Navigation
HIV: Human Immunodeficiency Virus
HR: Hazard Ratio
IQR: Interquartile Range
KEMRI: Kenya Medical Research Institute
LTFU: Lost to Follow-Up
mHealth: Mobile Health
mITT: Modified Intention-to-Treat
NASCOP: National AIDS and STI Control Program
NIH: National Institutes of Health
NINR: National Institute of Nursing Research
RD: Risk Difference
REDCap: Research Electronic Data Capture
SMART: Sequential Multiple Assignment Randomized Trial
SMS: Short Message Service
SOC: Standard of Care
SSRN: Social Science Research Network
STI: Sexually Transmitted Infection
TMLE: Targeted Maximum Likelihood Estimation
VL: Viral Load
WHO: World Health Organization

## References

1. Han S, Zhang Y, Yang X, Chai X, Guo J, Zhang L, et al. The effectiveness and sustainability of peer support interventions for persons living with HIV: a realist synthesis. BMJ Glob Health. 2023;8(2).

2. Mabuza BN, Petinger C, van Wyk B. Experiences and Outcomes of Peer Navigation and Support Interventions for Adolescents on HIV Treatment in Sub-Saharan Africa: A Qualitative Evidence Synthesis. Int J Environ Res Public Health. 2026;23(4).

3. Chem ED, Ferry A, Seeley J, Weiss HA, Simms V. Health-related needs reported by adolescents living with HIV and receiving antiretroviral therapy in sub-Saharan Africa: a systematic literature review. Journal of the International AIDS Society. 2022;25(8):e25921.

4. Hlophe LD, Tamuzi JL, Shumba CS, Nyasulu PS. Barriers and facilitators to anti-retroviral therapy adherence among adolescents aged 10 to 19 years living with HIV in sub-Saharan Africa: A mixed-methods systematic review and meta-analysis. PLoS One. 2023;18(5):e0276411.

5. Leshargie CT, Demant D, Burrowes S, Frawley J. The proportion of loss to follow-up from antiretroviral therapy (ART) and its association with age among adolescents living with HIV in sub-Saharan Africa: A systematic review and meta-analysis. PLoS One. 2022;17(8):e0272906.

6. Ahmed CV, Doyle R, Gallagher D, Imoohi O, Ofoegbu U, Wright R, et al. A Systematic Review of Peer Support Interventions for Adolescents Living with HIV in Sub-Saharan Africa. AIDS Patient Care STDS. 2023;37(11):535–59.

7. Mark D, Hrapcak S, Ameyan W, Lovich R, Ronan A, Schmitz K, et al. Peer Support for Adolescents and Young People Living with HIV in sub-Saharan Africa: Emerging Insights and a Methodological Agenda. Curr HIV/AIDS Rep. 2019;16(6):467–74.

8. Denison JA, Burke VM, Miti S, Nonyane BAS, Frimpong C, Merrill KG, et al. Project YES! Youth Engaging for Success: A randomized controlled trial assessing the impact of a clinic-based peer mentoring program on viral suppression, adherence and internalized stigma among HIV-positive youth (15-24 years) in Ndola, Zambia. PLoS One. 2020;15(4):e0230703.

9. Ketchaji A, Fokam J, Assah F, Ateba F, Wandji ML, Pamen JNB, et al. The impact of short message service reminders or peer home visits on adherence to antiretroviral therapy and viral load suppression among HIV-Infected adolescents in Cameroon: a randomized controlled trial. AIDS Res Ther. 2025;22(1):49.

10. Linnemayr S, Huang H, Luoto J, Kambugu A, Thirumurthy H, Haberer JE, et al. Text Messaging for Improving Antiretroviral Therapy Adherence: No Effects After 1 Year in a Randomized Controlled Trial Among Adolescents and Young Adults. Am J Public Health. 2017;107(12):1944–50.

11. MacCarthy S, Wagner Z, Mendoza-Graf A, Gutierrez CI, Samba C, Birungi J, et al. A randomized controlled trial study of the acceptability, feasibility, and preliminary impact of SITA (SMS as an Incentive To Adhere): a mobile technology-based intervention informed by behavioral economics to improve ART adherence among youth in Uganda. BMC Infect Dis. 2020;20(1):173.

12. Goldstein M, Archary M, Adong J, Haberer JE, Kuhns LM, Kurth A, et al. Systematic Review of mHealth Interventions for Adolescent and Young Adult HIV Prevention and the Adolescent HIV Continuum of Care in Low to Middle Income Countries. AIDS Behav. 2022:1–22.

13. Abiodun O, Ladi-Akinyemi B, Olu-Abiodun O, Sotunsa J, Bamidele F, Adepoju A, et al. A Single-Blind, Parallel Design RCT to Assess the Effectiveness of SMS Reminders in Improving ART Adherence Among Adolescents Living with HIV (STARTA Trial). J Adolesc Health. 2021;68(4):728–36.

14. Ivanova O, Wambua S, Mwaisaka J, Bossier T, Thiongo M, Michielsen K, et al. Evaluation of the ELIMIKA Pilot Project: Improving ART Adherence among HIV Positive Youth Using an eHealth Intervention in Mombasa, Kenya. Afr J Reprod Health. 2019;23(1):100–10.

15. Giovanelli A, Ozer EM, Dahl RE. Leveraging Technology to Improve Health in Adolescence: A Developmental Science Perspective. J Adolesc Health. 2020;67(2s):S7–s13.

16. Berg RC, Page S, Øgård-Repål A. The effectiveness of peer-support for people living with HIV: A systematic review and meta-analysis. PLoS One. 2021;16(6):e0252623.

17. Abuogi LL, Kulzer, J.K., Akama, E., Odeny, T.A., Eshun-Wilson, I., Petersen, M., Shade, S.B., Montoya, L.M., Beres, L.K., Iguna, S., Adhiambo, H.F., Osoro, J., Opondo, I., Sang, N., Kwena, Z., Bukusi, E.A., Geng, E. . Adapt for Adolescents: Protocol for a sequential multiple assignment randomized trial to improve retention and viral suppression among adolescents and young adults living with HIV in Kenya. . SSRN. 2022.

18. Akama EO, Beres LK, Kulzer JL, Ontuga G, Adhiambo H, Bushuru S, et al. A youth-centred approach to improving engagement in HIV services: human-centred design methods and outcomes in a research trial in Kisumu County, Kenya. BMJ Glob Health. 2023;8(11).

19. Kwena ZA, Oketch BA, Beres LK, Lewis-Kulzer J, Akama EO, Sang NM, et al. User-informed tailoring of electronic and in-person peer navigation strategies to improve retention in HIV care for adolescents and young adults: a qualitative inquiry. AIDS Care. 2024;36(7):993–1001.

20. Kenya Ministry of Health. Adolescent’s Package of Care in Kenya: A Health Care Provider Guide to Adolescent Care. National AIDS and STI Care Program (NASCOP), Kenya Ministry of Health. Nairobi, Kenya; 2014.

21. Kenya Ministry of Health. Guidelines on Use of Antiretorivrals for Treating and Preventing HIV in Kenya. National AIDS and STI Control Program (NASCOP), Kenya Ministry of Health. Nairobi, Kenya; 2018.

22. Kenya Ministry of Health. Kenya HIV Prevention and Treatment Guidelines, 2022. National AIDS and STI Control Program (NASCOP), Kenya Ministry of Health. Nairobi, Kenya;2022.

23. Lendle SD, Schwab, J., Petersen, M.L., van der Laan, M. J. ltmle: an R package implementing targeted minimum loss-based estimation for longitudinal data. Journal of Statistical Software. 2017;81(1).

24. A package for survival analysis in R. [Internet]. 2022. Available from: https://cran.r-project.org/web/packages/survival/index.html.

25. Mukuku O, Govender K, Wembonyama SO, Kiakuvue YN. Magnitude and characteristics of unsuppressed HIV viral load in children and adolescents on antiretroviral therapy in sub-Saharan Africa: a systematic review and meta-analysis. The lancet HIV. 2025;12(7):e506–e21.

26. Chory A, Boal A, Sawarkar S, Aluoch J, Embleton L, Ott M, et al. Bridging systems and selves: a qualitative exploration of peer navigation as a developmentally tailored engagement strategy for adolescent HIV services. BMC health services research. 2026;26(1).

27. Steward WT, Agnew E, de Kadt J, Ratlhagana MJ, Sumitani J, Gilmore HJ, et al. Impact of SMS and peer navigation on retention in HIV care among adults in South Africa: results of a three-arm cluster randomized controlled trial. Journal of the International AIDS Society. 2021;24(8):e25774.

28. Stankievich E, Malanca A, Foradori I, Ivalo S, Losso M. Utility of Mobile Communication Devices as a Tool to Improve Adherence to Antiretroviral Treatment in HIV-infected Children and Young Adults in Argentina. Pediatr Infect Dis J. 2018;37(4):345–8.

29. Hacking D, Mgengwana-Mbakaza Z, Cassidy T, Runeyi P, Duran LT, Mathys RH, et al. Peer Mentorship via Mobile Phones for Newly Diagnosed HIV-Positive Youths in Clinic Care in Khayelitsha, South Africa: Mixed Methods Study. J Med Internet Res. 2019;21(12):e14012.

30. Njuguna I, Neary J, Mburu C, Black D, Beima-Sofie K, Wagner AD, et al. Clinic-level and individual-level factors that influence HIV viral suppression in adolescents and young adults: a national survey in Kenya. Aids. 2020;34(7):1065–74.

31. Kidwell KM, Almirall D. Sequential, Multiple Assignment, Randomized Trial Designs. JAMA : the journal of the American Medical Association. 2023;329(4):336–7.

32. Greenleaf AR, Millington M, Robles-Torres L, Asiimwe F, Diakabana H, Francis SD, et al. Mobile phone ownership among young adults in seven Southern African countries. J Glob Health. 2025;15:04123.

33. Wang D, Shinde S, Drysdale R, Vandormael A, Tadesse AW, Sherfi H, et al. Access to digital media and devices among adolescents in sub-Saharan Africa: A multicountry, school-based survey. Matern Child Nutr. 2025;21 Suppl 1(Suppl 1):e13462.

